# Assisting the Radiologist: Lateralizing MRI Negative Temporal Lobe Epilepsy Using Deep Learning

**DOI:** 10.64898/2026.11.28.26368855

**Authors:** Erik Kaestner, Jay Sawant, Kyle A. Hasenstab, Adam Schadler, Donatello Arienzo, Sean Hatton, Ezequiel Gleichgerrcht, Taha Gholipour, Anees Abrol, Reihaneh Hassanzadeh, Sophia I. Thomopoulos, Clarissa L. Yasuda, Lucas Scárdua-Silva, Marina K. M. Alvim, Patrick Moloney, Andre Altmann, Helena Martins Custodio, Ev-Christin Heide, Nishant Sinha, Alice Ballerini, Julie Absil, Sara Larivière, Kai M. Schubert, Carolina Ferreira-Atuesta, Gian Marco Duma, Raphaël Christin, Elisa Barbi, Renzo Guerrini, Theodor Rüber, Rainer Surges, Tobias Bauer, Benjamin Sinclair, Jacob Bunyamin, Merran R. Courtney, Meng Law, Angelo Labate, Pasquale Striano, Lucy Vivash, Terence J. O’Brien, Matteo Lenge, Luca Saba, Jonathan K. Kleen, Paolo Bonanni, Leigh N. Sepeta, Marian Galovic, Emanuele Bartolini, Victoria Ives-Deliperi, Boris C. Bernhardt, Pascal Martin, Chantal Depondt, Travis Stoub, Anna Elisabetta Vaudano, Stefano Meletti, Ruben Kuzniecky, Luis Concha, Anto I. Bagić, Kathryn A. Davis, Richard J. Staba, Niels KN Focke, Heath Pardoe, Patricia C. Dugan, Orrin Devinsky, Daniel L. Drane, Zhiqiang Zhang, Antonio Gambardella, Alexandra Parashos, Fernando Cendes, Paul M. Thompson, Sanjay M. Sisodiya, Vince D Calhoun, Leonardo Bonilha, Carrie R. McDonald, the ENIGMA-Epilepsy Working Group

## Abstract

**Objective:** In temporal lobe epilepsy, MRI is read as qualitatively negative for mesial temporal sclerosis by the radiologist in up to half the cases, and quantitative hippocampal volumetry is often normal in these patients. We assessed whether deep learning could identify lateralizing imaging features concordant with the seizure focus when both the radiologist’s read and volumetry are negative, and whether more advanced models gain most in these patients.

**Methods:** We analyzed 3,204 T1-weighted scans (1,848 patients, 1,356 controls) from 26 institutions on five continents. Patients were partitioned by the radiologist’s read and by control-referenced hippocampal volumetry. Four convolutional neural networks crossed input (two-dimensional slices versus three-dimensional volumes) with model type (single network versus multi-task consensus), from Basic (2D/single) to Advanced (3D/consensus), evaluated by ten repeats of five-fold cross-validation. Integrated gradients identified the regions influencing predictions.

**Results:** Lateralization accuracy rose from 76.0% for the Basic model to 82.9% for the Advanced model (p<.001). Where the radiologist’s read and volumetry were both positive, both models were near ceiling (96.6%; no gain). Where both were negative, the Advanced model reached 76.5%, 10.7 percentage points above the Basic model (p<.001). In patients the radiologist read as negative, volumetry lateralized at chance (area under the curve .499), whereas the Advanced model reached .862 (p<.001). Attribution concentrated in the amygdala, hippocampus, and thalamus.

**Interpretation:** In patients with negative radiologist reads and normal-appearing hippocampal volumes, a deep learning model still finds lateralizing imaging features. Deep learning assistance appears most useful where current imaging reads are negative.

## Introduction

Temporal lobe epilepsy (TLE) is the most common focal epilepsy in adults^1,2^. In TLE, structural MRI offers a quick, non-invasive chance at an early localization hypothesis^3^. For TLE with a suspected mesial temporal focus, a radiologist performs a qualitative assessment (e.g., lateralized mesial temporal sclerosis; MTS)^3^ while hippocampal volumetry may contribute quantitative radiological assistance, available clinically through tools such as NeuroQuant^4,5^. However, in current clinical practice up to 50% of patients are read as radiologically MTS-negative (referred to here as MTS−)^1,6^.

MTS− patients therefore represent a treatment gap. These patients more often require invasive monitoring^7^, and are less often offered surgery^8^ despite outcomes that can approach those of MTS+ patients if a focus is found^9,10^. Indeed, up to half of those labeled MTS− show MTS on histopathology^11–13^. Therefore, many radiological MTS− patients appear to represent a subtle MTS phenotype and if this signal could be identified on MRI by a radiological AI assistant, it would greatly aid the neuroradiologist and surgical epilepsy team.

Decades of quantitative imaging have demonstrated that TLE is frequently characterized by both focal and diffuse pathology that extends well beyond the hippocampus^14^, with a signal that is often subtle on an individual scan but consistent across cohorts, even in MTS− patients^1,15^. While existing clinical reads cannot leverage this pattern, computer vision models (e.g., convolutional neural networks; CNNs) have demonstrated the ability to identify lateralizing imaging features and detect MTS^6,16–21^. Critically, our previous study demonstrated that model accuracy remains high distinguishing TLE from healthy controls in patients labeled MTS− by the radiologist but later confirmed TLE by achieving seizure-freedom following a destructive surgery^6,22^. This is strong preliminary evidence that computer vision models can recover the subtle signal of TLE that exists below human discernable vision.

However, AI model development has outpaced clinical validation, with architectures proliferating faster than demonstration of their clinical utility^23,24^. Our team has identified several technical dimensions that increase accuracy^17,18^, such as using whole-brain 3D image volumes rather than individual 2D slices. Here we add a new multi-task consensus model which combines what networks trained on different comparisons have learned (e.g., patients versus controls, left versus right TLE), so that the final lateralization decision incorporates multiple views of the abnormality. It is unclear how these advances specifically affect the evaluation of MTS− patients.

Here we ask: Do more advanced architectures improve the lateralization of TLE on MRI when clinical reads are negative? We trained CNNs on 3,204 T1-weighted MRIs from 26 imaging sites (1,848 patients with TLE and 1,356 healthy controls), comparing a Basic model (2D slices, single network) with an Advanced model (whole-brain 3D volumes, multi-task consensus; Figure 1). We address three questions: 1) Can volumetry lateralize TLE in patients the radiologist reads as negative (i.e., MTS-)? 2) Do the Advanced model’s accuracy gains over the Basic model concentrate in patients negative on radiological and volumetry reads? 3) Which brain regions most influence the model’s lateralization?

**Figure 1.**
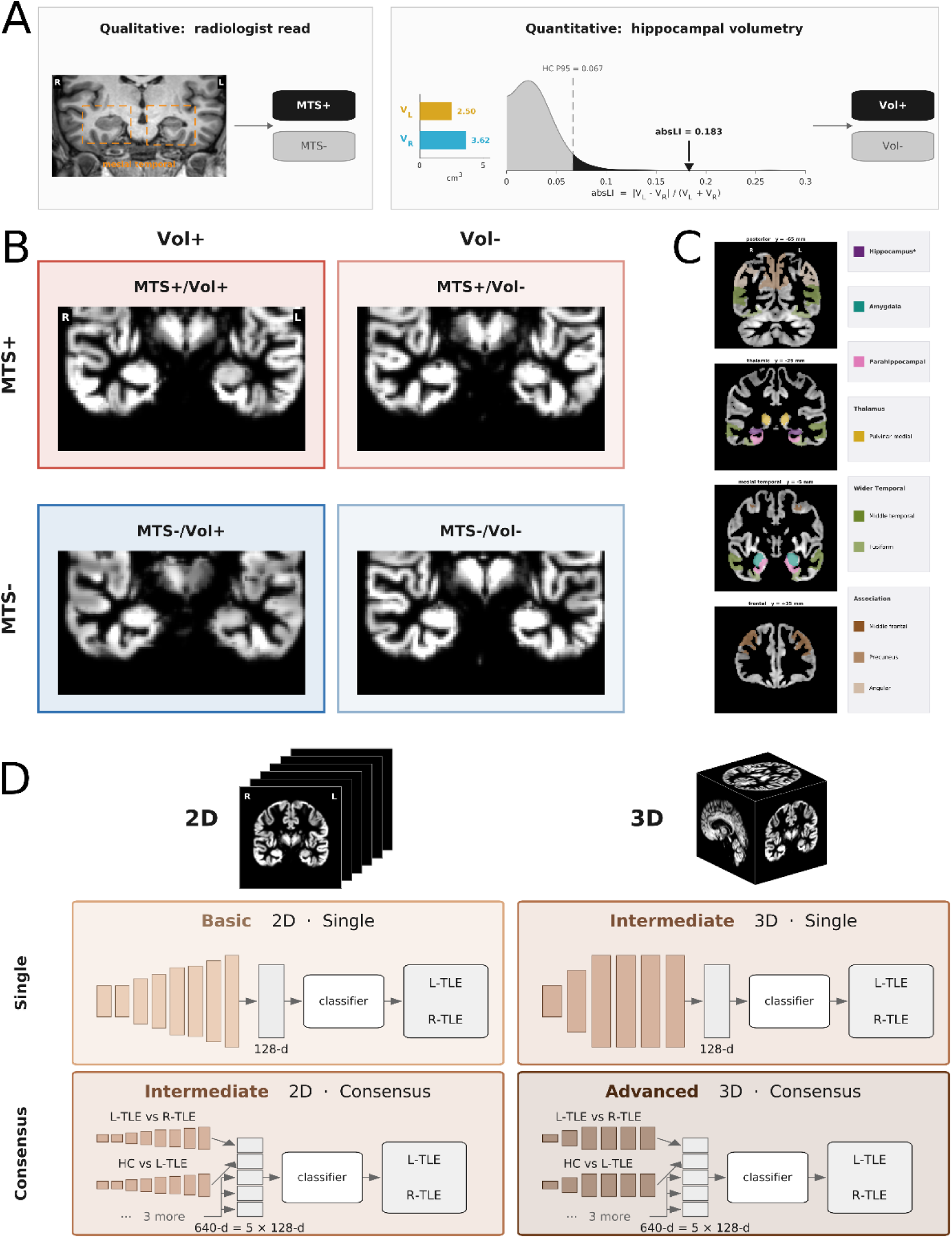
Study design: two clinical reads, the anatomy they are read against, and four model architectures. **A)** The two model-independent reads of the same hippocampi. The radiologist’s qualitative read of the mesial temporal region (dashed boxes) gives MTS+ or MTS−. Hippocampal volumetry gives a laterality index absLI = |V_L − V_R| / (V_L + V_R). Values outside a healthy control distribution (dashed line) are Vol+. **B)** The two reads define a four-cell space each illustrated with a single patient per cell at that cell’s median absLI, processed through CAT12. Cell colors are used throughout the paper (brick MTS+, navy MTS−, saturated Vol+, pale Vol−). **C)** The nine AAL3 regions making up the six a-priori region of interest anatomical composites. Hippocampus* denotes this as the ROI that defines the four-cell space. **D)** The four lateralization architectures as a dimensionality × model-type factorial. The complexity ramps from Basic to Advanced, represented using sienna gradients. The dimensionality columns are 2D slice input (left) or whole-brain 3D input (right), crossed with Model Type of either a Single network trained end to end (top) or a Consensus ensemble of five frozen base networks whose 128-d embeddings concatenate to 640-d for a classifier (only two of the five models are drawn).

## METHODS

### Participants and datasets

A total of 3,204 participants (healthy controls [HC], n=1,356; left TLE [L-TLE], n=1,071; right TLE [R-TLE], n=777) were drawn from three multi-site neuroimaging databases representing 26 distinct institutions across North America, South America, Europe, Asia and Africa: the ENIGMA-Epilepsy working group (n=2,298)^25^, the Connectome Abnormalities to Predict Epilepsy Surgery cohort (CAPES, n=748)^6^, and the Epilepsy Connectome Project (ECP, n=158)^26^. Controls were screened for the absence of a major neurological or psychiatric disorder and the absence of a structural brain abnormality on MRI. Patients had unilateral TLE diagnosed by a multidisciplinary consensus at each site in accordance with International League Against Epilepsy criteria^27^. Patients with other major neurological disorders or space-occupying lesions were excluded. MTS+ and MTS− were determined by neuroradiological reads conducted at each site (MTS+ if present; MTS- where explicitly absent), which were available for 1,356 of 1,848 patients. Each contributing site obtained approval from its local ethics committee according to local requirements. Analysis of the pooled, de-identified data was approved by the UC San Diego IRB (protocol #804167).

### MRI acquisition and image processing

Scanner type and acquisition parameters were heterogeneous across datasets and institutions (Supplementary Table S1). T1-weighted images were processed with Nii_preprocess (https://github.com/neurolabusc/nii_preprocess) using SPM12 (version 7771; https://www.fil.ion.ucl.ac.uk/spm/software/spm12/) and CAT12 (version 2000; http://www.neuro.uni-jena.de/cat12/)^28^: normalization into MNI152 space, tissue segmentation, and modulation by the Jacobian determinant at 1.5 mm isotropic resolution. Preprocessing for the model is in Supplementary Methods “Model Image Preprocessing”.

### Models: Artificial Neural Network Architecture

We produced four models (Figure 1D) by crossing input dimensionality (2D versus 3D) and model type (Single versus Consensus), spanning Basic (2D / Single), two Intermediate configurations (2D / Consensus, 3D / Single), and Advanced (3D / Consensus). Models were implemented in PyTorch (version 2.2.2; https://pytorch.org) and torchvision (version 0.17.2; https://github.com/pytorch/vision)^29^.

#### Dimension axis (3D versus 2D)

The 2D backbone was EfficientNetV2-L (https://github.com/pytorch/vision/blob/main/torchvision/models/efficientnet.py)^30^, initialized from ImageNet pre-trained weights which was found to be the most accurate 2D model in our previous work^18^. The 3D backbone in this study was a fully convolutional network of six Conv3D–BatchNorm–MaxPool–ReLU blocks (filter widths 64, 128, 256, 256, 256, 256; 3 × 3 × 3 kernels; max pooling omitted after the final block) applied to the whole volume and trained from random initialization. In both backbones, global average pooling was followed by a linear projection to a 128-dimensional embedding and a linear classifier producing a single logit with sigmoid activation.

#### Type Axis (Single versus Multi-task Consensus)

Alongside the 2D vs 3D comparison, our novel methodological test in this project is the consensus model. Because different classification tasks appear sensitive to different aspects of the underlying pathology^18^, combining their latent spaces could capture a more complete picture of the pathological signature than any single task-specific model alone. Indeed, in our previous paper, we demonstrated that MRI signatures associated with TLE detection (HC vs TLE) and TLE lateralization (L-TLE and R-TLE) produced different model foci^18^.

Single task models used one backbone trained end to end on the lateralization task. Consensus models combined five backbones of the same family, each trained independently on a different labeling of the same images (HC versus TLE, HC versus L-TLE, HC versus R-TLE, L-TLE versus R-TLE, and three-class HC / L-TLE / R-TLE; Figure 1D). The five frozen 128-dimensional embeddings were concatenated into a 640-dimensional vector and passed to a meta-classifier (640 → 1024 → 1, ReLU activation, sigmoid output).

### Model evaluation

Model training and scoring used the side of TLE assigned by each site’s multidisciplinary team from electrical-clinical data, available for all 1,848 patients. Throughout, “lateralization” by a model or by volumetry means agreement with the clinical consensus side. Each model configuration was tested on 10 runs, with each run a repetition of 5-fold cross validation, for 50 model datapoints (10 runs × 5 folds). Each run had a different partition based on a different random seed. Within each run, all models were trained and tested on identical folds. Sites were shared across training and test folds. All consensus-model components were trained exclusively within each training partition. Each patient only contributed a single scan. We evaluated performance at two levels. First, at the model level, accuracy was our primary outcome with macro-F₁ and macro one-versus-rest AUC secondary metrics, all computed within each cross-validation fold, giving 50 values per model. Next, at the patient level, we averaged each model’s confidence of the patient’s true class across the ten runs, giving one cross-validated confidence per participant per model on a 0–100 scale. Participants were “correctly classified” when their true class probability exceeded 50.

### Feature attribution and visualization

Attribution maps^31^ were computed for each participant only when that participant was in the held-out test fold to ensure that maps were computed from a model that had not seen the participant during training. Voxelwise attribution maps were computed with integrated gradients^32,33^ in Captum (https://github.com/meta-pytorch/captum)^34^, using an all-zero baseline and 50 interpolation steps, for the Basic (2D/Single) and Advanced (3D/Consensus) models. Each voxel’s value is its intensity multiplied by the model’s sensitivity to that voxel, averaged over 50 steps between a blank (all zeros) image and the patient’s image. The sign indicates whether tissue at that voxel pushed the model’s output toward right- or left-sided TLE, and the magnitude indicates how strongly. An integrated gradients method was selected because in structural neuroimaging it has been found to localize disease-relevant anatomy more faithfully than other gradient-based attribution methods^33^.

For quantitative region of interest (ROI) analyses ROI values were extracted by averaging integrated gradients within each ROI in the AAL3 atlas^35^. ROIs were assigned ipsilateral and contralateral to TLE side so that L- and R-TLE participants could be pooled. First, we analyzed data as a global attribution magnitude [ (|ipsi| + |contra|) / 2] which assessed laterality-free magnitude (i.e., does the model use this region?). Second, we looked at hemispheric contrast, D=|ipsi-contra|, to assess how strongly regions separate by hemisphere. Magnitudes were summarized over an a-priori panel of six anatomical composites (Figure 1C). Qualitatively, maps in Figures 3C and 4E were smoothed and thresholded for display only (Supplementary Methods “How the Attribution Maps Were Displayed”).

### Analysis Axes

Three axes of the same scan are compared throughout: 1) the radiologist’s (i.e., MTS+ and MTS−), 2) quantitative hippocampal volumetry (i.e., Vol+ and Vol-), and 3) the model’s classification. Across these three axes, 1,327 patients had both a known radiological MTS read and valid hippocampal volumetry (492 have unknown MTS status and 29 have known MTS but no volumetry output). This 1,327 cohort is referred to as the “clinical read cohort”. Variable availability differed across sites, so denominators differ across rows of Table 1.

**Table 1.** Clinical and Demographic Features of the Full Cohort.

|  | HC | L-TLE | R-TLE | HC vs TLE Stats | L-TLE vs R-TLE Stats |
|---|---|---|---|---|---|
| N | 1356 | 1071 | 777 |  |  |
| Age, median years [IQR] | 31.0 [25.0-44.0] | 38.0 [28.0-47.0] | 38.4 [30.0-48.0] | z = -9.57; P<.001, r = -0.20 | z = -1.38; P = 0.169, r = -0.04 |
| Sex (Male/Female) | 561/770 | 451/613 | 314/452 | FET; P = 0.855, V = 0.00 | FET; P = 0.565, V = 0.01 |
| Handedness (Right/Left/Ambi) | 579/32/1 | 504/72/9 | 352/34/6 | FFH; P<.001, V = 0.12 | FFH; P = 0.184, V = 0.06 |
| Mesial temporal sclerosis (yes/no) | - | 412/381 | 280/283 | - | FET; P = 0.440, V = 0.02 |
| Engel outcome, operated (I/II-IV) | - | 187/93 | 157/67 | - | FET; P = 0.443, V = 0.04 |
| Age at seizure onset, median years [IQR] | - | 17.0 [8.0-26.0] | 17.0 [8.2-26.8] | - | z = -0.87; P = 0.387, r = -0.03 |
| Epilepsy duration, median years [IQR] | - | 17.8 [7.0-29.9] | 17.0 [7.4-29.5] | - | z = -0.30; P = 0.761, r = -0.01 |
| Number of ASMs, median [IQR] | - | 2.0 [1.0-3.0] | 2.0 [2.0-3.0] | - | z = -1.96; P = 0.050, r = -0.10 |
| Total intracranial volume, median mL [IQR] | 1434 [1339-1547] | 1418 [1318-1541] | 1407 [1292-1530] | z = 3.43; P<.001, r = 0.07 | z = 1.17; P = 0.244, r = 0.03 |
| Image quality rating, median [IQR] | 2.25 [2.07-2.48] | 2.34 [2.14-2.57] | 2.34 [2.14-2.53] | z = -7.14; P<.001, r = -0.15 | z = 0.77; P = 0.439, r = 0.02 |
| Surface Euler number, median [IQR] | 3 [2-3] | 3 [2-3] | 3 [2-3] | z = -4.30; P<.001, r = -0.09 | z = 0.03; P = 0.974, r = 0.00 |

Categorical variables are listed as N. Continuous variables are listed as Median [IQR].
HC=Healthy Control; TLE=Temporal Lobe Epilepsy; MTS=Mesial Temporal Sclerosis; ASM=Anti-Seizure Medication; IQR=Inter-Quartile Range; FFH=Fisher-Freeman-Halton test; FET=Fisher’s Exact Test

#### Radiological axis

Patients were MTS+ or MTS− based on radiologist call.

#### Volumetric axis

From the CAT12 hippocampal grey-matter volumes we computed the hippocampal laterality index, absLI=|L − R| / (L + R), and total hippocampal volume normalized by total intracranial volume (Figure 1A). The Vol+ and Vol- groups were defined by two cutoffs defined by the cohort’s HC. Patients were Vol+ if absLI exceeded the 95th control percentile (lateralized) and/or if total hippocampal volume fell below the 5th control percentile (atrophic)^36,37^. Otherwise, they were considered Vol−. Bilateral atrophy was included because it represents abnormal hippocampi despite having a weaker laterality signal. These are patients with potential bilateral pathology but were determined to have unilateral TLE by clinical team consensus at the contributing site. Because the Vol+ and Vol− groups are defined by hippocampal volume, any hippocampal tests of volume are reported for reference only.

#### Concordance space

Crossing the two model-independent axes gives four cells: MTS+/Vol+, MTS+/Vol−, MTS−/Vol+, and MTS−/Vol− (Figure 1B).

### Statistical analysis

#### Conventions

Analyses used MATLAB R2023a. All tests were two-sided with α=0.05 and report an effect size with a 95% confidence interval. Tests addressing one question were declared as a family and Holm-adjusted. Group comparisons used rank-based or exact tests; procedures, effect sizes and interval methods for each analysis are given in Supplementary Methods “Statistical Procedures”.

#### Clinical Partition

Radiological and volumetric read agreement was quantified by Cohen’s κ.

#### Models

The Advanced model (3D / Consensus) was compared with each simpler model across the 50 paired cross-validation folds in two ways: 1) The frequency distribution comparison index (FDCI; the percentage of folds in which the Advanced model scored higher, with ≥75% taken as a reliable improvement)^21,38^; 2) Because folds are not independent, *p*-values were derived from a Nadeau-Bengio corrected resampled t-test^38,39^, Holm-adjusted across the three contrasts per metric. Dimensionality, model-type and interaction effects were tested the same way, with η² reported descriptively.

#### Model Value Added

The change between Basic and Advanced models was tested by McNemar’s exact test, Holm-adjusted. Next, we decomposed the Advanced-minus-Basic change in accuracy into a dimensionality and a model-type component. The dimensionality component is the mean accuracy of the two 3D models minus that of the two 2D models, similarly the model-type component is the mean of the two Consensus models minus that of the two Single models. Finally, the Advanced model and hippocampal volumetry were compared as lateralizing markers within MTS+ and MTS− strata with the difference between their areas under the curve tested by a paired bootstrap over 2000 resamples of patients.

## RESULTS

### Demographics

In both the full cohort (Table 1) and the clinical read cohort (Supplementary Table 2), L-TLE and R-TLE did not differ on any demographic or clinical variable (all *p*>.05). Controls and patients differed in age, image quality metrics and handedness (all *p*<.001), all with small effect sizes (rank-biserial r = 0.09–0.24; Cramér’s V = 0.12).

### Clinical Partition

#### The radiological and volumetric reads

Of the 716 patients labeled Vol+, 641 were asymmetric and 75 were bilaterally atrophic but without elevated asymmetry (Figure 2A). Figure 2B shows that crossing MTS+/- and Vol+/-, the MTS−/Vol- group composed 35% of the sample. The remaining 3 cells were MTS+/Vol+ (39%), MTS+/Vol- (11%), and MTS−/Vol+ (15%). Overall, MTS and Vol reads disagreed on 25.9% of patients, agreement labeled moderate (κ=0.481, 95% CI 0.433–0.529).

**Figure 2.**
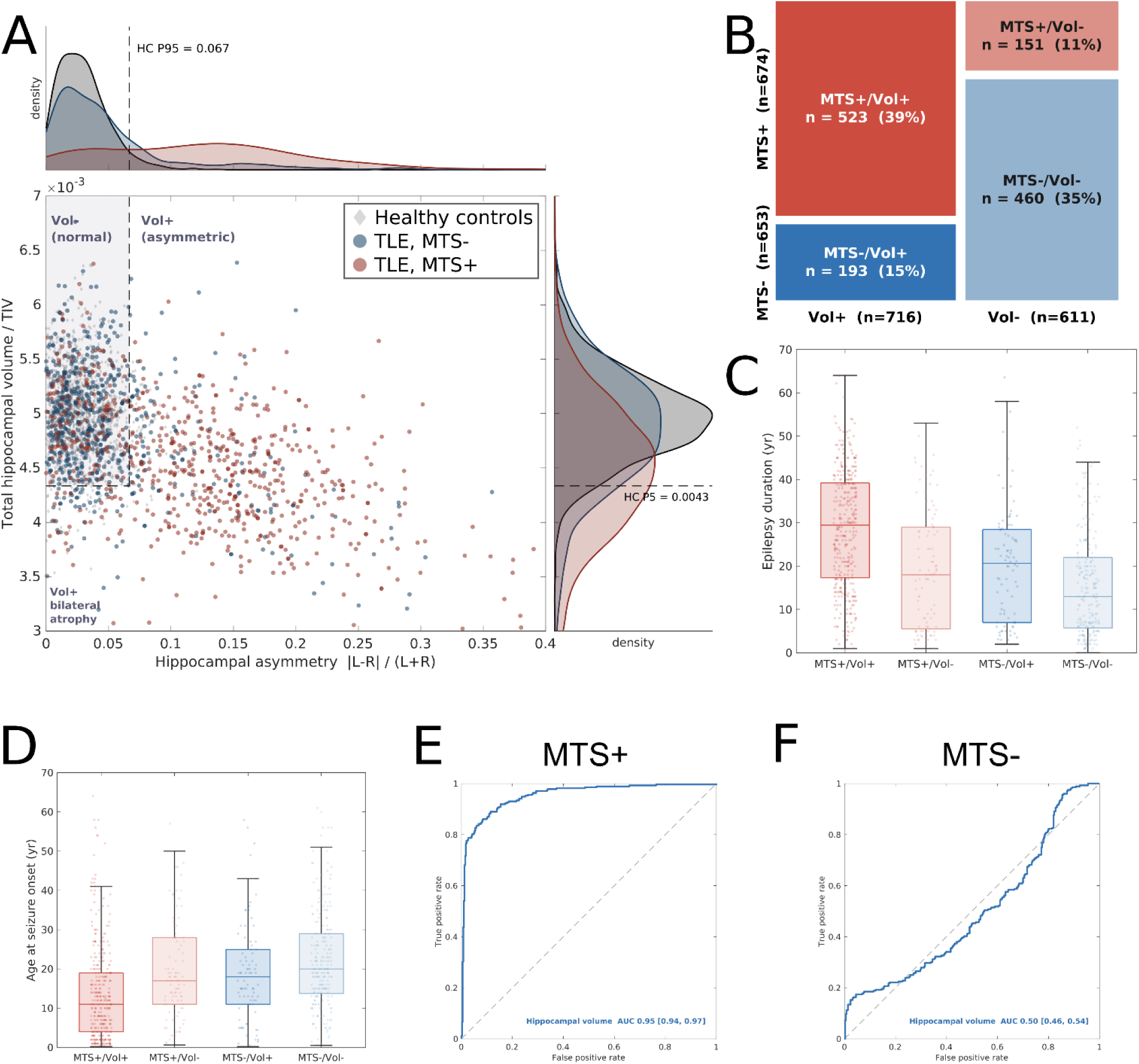
The radiologist and hippocampal volumetry partition patients into four clinical cells. Patients are colored by the radiological read of mesial temporal sclerosis (MTS+: deep brick, MTS−: deep navy). **A)** Scatterplot of hippocampal laterality index (absLI) and intracranial-volume-corrected hippocampal volume. The dashed box and shaded region is the Vol+/Vol− boundary, set at the 65th and 5th percentile values of the healthy controls in which Vol- is defined. All patients outside this box are labeled Vol+. **B)** The resulting 2x2 space defined by MTS+/- and Vol+/-, tile area proportional to N. **C)** Epilepsy duration by clinical cell. **D)** Age at seizure onset by clinical cell. **E)** Lateralization receiver operating characteristic curves for hippocampal volumetry within the MTS+ stratum (R-TLE as positive class). **F)** Same ROC curves within the MTS− stratum.

#### Clinical Phenotypes of the four cells

Figure 2C-D illustrates that the MTS−/Vol- group had shorter duration and later age of onset than MTS+/Vol+. Median duration fell from 29.5 years in MTS+/Vol+ to 13.0 years in MTS−/Vol- cell (Kruskal–Wallis, p<.001, ε²=0.176) while for age of onset the median age at onset rose from 11.0 years in the MTS+/Vol+ cell to 20.0 in the MTS−/Vol- cell (Kruskal–Wallis, p<.001, ε²=0.118).

#### Laterality Discrimination by Hippocampal Volumetry

Figure 2E and Figure 2F display lateralization AUC for hippocampal volume, split based on MTS+/- status. For MTS+ (n=674), hippocampal volumetry yielded high accuracy (AUC=.952, 95% CI .936–.968). However, within MTS− (n=653), volumetry interval included .50 (AUC=.499, .456–.542).

### Models

#### Accuracy along the Basic to Advanced models

Fold accuracy rose monotonically across the Basic-to-Advanced axis (Figure 3A and Table 2), from 76.0% (SD=2.98) for the Basic model (2D/Single) through 82.9% (SD=1.72) for the Advanced model (3D/Consensus). The Advanced model outperformed the Basic model accuracy in every fold (FDCI 100%; +6.9 percentage points, 95% CI 3.3 to 10.4, p<.001), an improvement of 127 patients. Figure 3B displays the main effects of dimensionality (2D versus 3D) and model type (single versus consensus). For dimensionality, 3D had an accuracy increase of 4.37 percentage points (95% CI 1.44 to 7.30, p=.004; η²=0.392). For model type, Consensus had an estimated mean accuracy increase +2.49 percentage points (95% CI 0.51 to 4.48, p=.015; η²=0.127). The interaction term was not significant (η²=0.007, p=.55).

**Figure 3.**
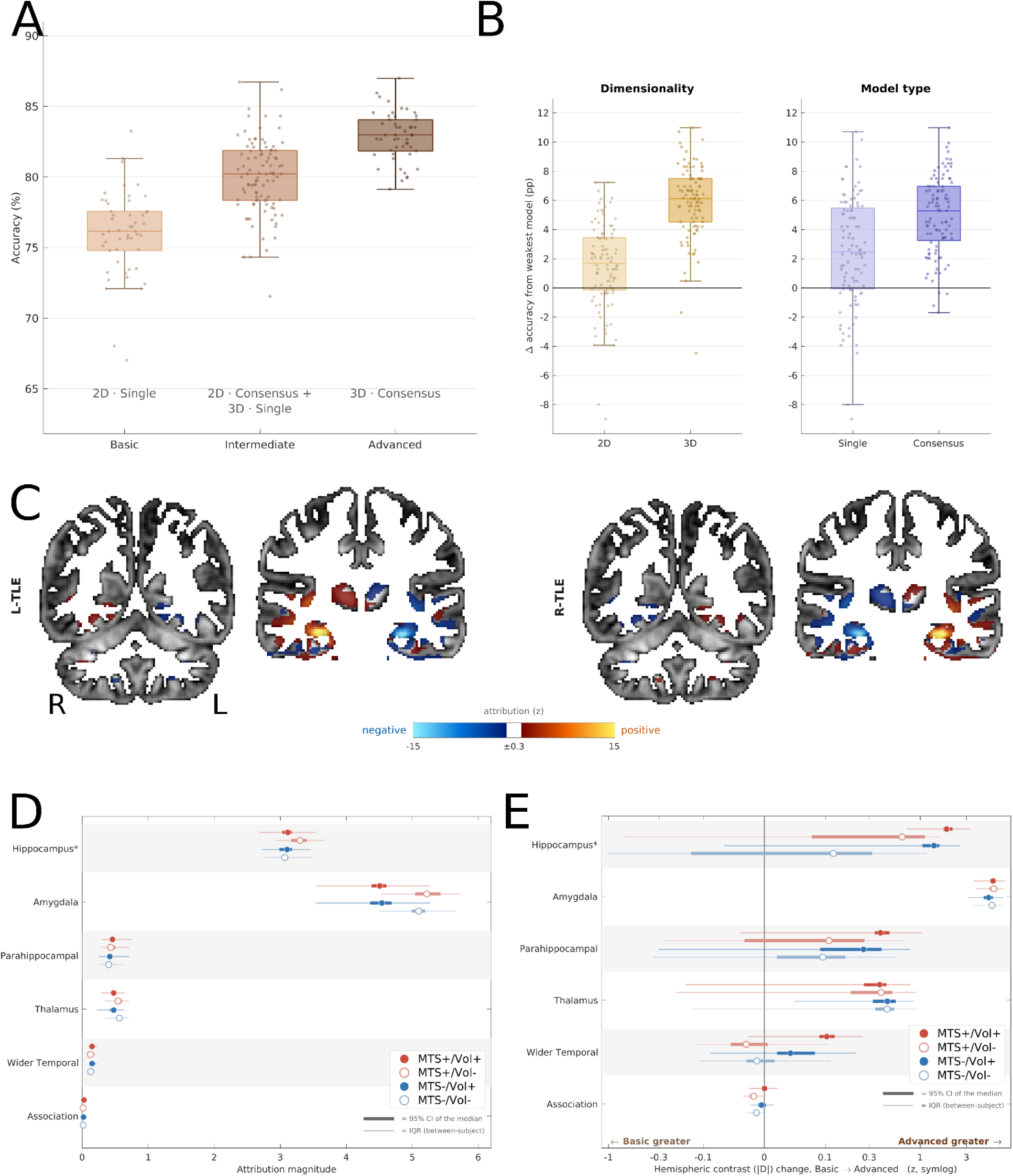
Lateralization accuracy rises along a Basic-to-Advanced model axis, with the Advanced model concentrating its attribution into the mesial temporal core. **A)** Fold accuracy for the four models of the 2x2 design grouped into three complexity tiers on a sienna ramp (Intermediate pools 2D/Consensus and 3D/Single). Each point represents one of the 50 folds for each model. **B)** The same folds recut by dimensionality (amber) and model type (indigo), as change from the weakest model in percentage points (pp). **C)** Grand-mean integrated-gradients attribution for the Advanced model in two coronal slices, L-TLE patients on the left and R-TLE on the right, on one common scale (warm positive, cool negative). **D)** Attribution magnitude in the six ROI composites split into the four clinical cells. **E)** Within-patient change in hemispheric contrast from the Basic to the Advanced model on a symlog axis. (|D| = |ipsi − contra|). Positive means higher in the Advanced model.

**Table 2.** Task Performance Comparison of Models.

| **Model Type** | **Accuracy** | **Balanced accuracy** | **L-TLE accuracy** | **R-TLE accuracy** | **F1** | **ROC AUC** |
|---|---|---|---|---|---|---|
| 2D / Single (Basic) | 76.0 (3.0) | 74.6 (3.5) | 83.6 (8.9) | 65.5 (12.5) | 74.6 (3.8) | 0.86 (0.02) |
| 2D / Consensus | 79.1 (2.0) | 78.5 (2.1) | 82.0 (4.9) | 75.1 (5.9) | 78.5 (2.1) | 0.88 (0.02) |
| 3D / Single | 81.0 (2.8) | 80.2 (2.8) | 85.2 (5.3) | 75.1 (6.5) | 80.3 (2.8) | 0.89 (0.02) |
| 3D / Consensus (Advanced) | 82.9 (1.7) | 82.4 (1.8) | 85.6 (3.4) | 79.1 (4.2) | 82.4 (1.8) | 0.91 (0.01) |
| vs 2D / Single (Basic) | FDCI: 100%;<br>NB: *p*<.001 | FDCI: 100%;<br>NB: *p*<.001 | FDCI: 52%;<br>NB: *p*=1.0 | FDCI: 82%;<br>NB: *p*=.133 | FDCI: 100%;<br>NB: *p*=.002 | FDCI: 100%;<br>NB: *p*<.001 |
| vs 2D / Consensus | FDCI: 90%;<br>NB: *p*=.017 | FDCI: 96%;<br>NB: *p*=.012 | FDCI: 72%;<br>NB: *p*=.746 | FDCI: 70%;<br>NB: *p*=.481 | FDCI: 94%;<br>NB: *p*=.014 | FDCI: 96%;<br>NB: *p*=.005 |
| vs 3D / Single | FDCI: 82%;<br>NB: *p*=.092 | FDCI: 86%;<br>NB: *p*=.065 | FDCI: 44%;<br>NB: *p*=1.0 | FDCI: 70%;<br>NB: *p*=.481 | FDCI: 84%;<br>NB: *p*=.073 | FDCI: 92%;<br>NB: *p*=.019 |

Performance Cells: Mean (StDev).
FDCI: Frequency Distribution Comparison Index [ (# of times Advanced Model > [competing model] / total # of Folds)\*100]; 75% or more is taken as a reliable improvement. NB: p-values are from the corrected resampled t-test (Nadeau and Bengio). *p* Holm-adjusted across the three contrasts within each metric.

#### The attribution signature of the Advanced model

Figure 3C displays the lateralized average attribution signal for L- and R-TLE patients. L- and R-TLE gave near-mirror-image profiles, with most attribution in the hippocampus and amygdala but also present in more distributed structures. In the displayed hippocampal slice, attribution was negative in the ipsilateral hippocampus and positive in the contralateral hippocampus. This suggests that preserved contralateral hippocampal tissue influenced the model toward TLE on the ipsilateral side.

Figure 3D quantifies the attribution magnitude in the Advanced model, confirming that the Advanced model displayed a primarily amygdala-hippocampal focus, with a lesser focus on the parahippocampal cortex and thalamus. Attribution was dominated by the amygdala (4.5–5.2 within-subject SD from each patient’s whole-brain mean) and hippocampus (3.1–3.3). The thalamus (0.48–0.56) and parahippocampal cortex (0.40–0.46) were lesser attribution targets, with minimal attribution given to the wider temporal (0.12–0.15) or association cortices (0.013–0.025). In MTS−/Vol- patients, the Advanced model had higher attribution than MTS+/Vol+ in both the amygdala (median 5.10 vs 4.51, r=.33, *p*<.001) and thalamus (0.56 vs 0.48, r=.11, *p*<.05). In contrast, MTS−/Vol- patients had lower attribution than MTS+/Vol+ in the parahippocampal (0.40 vs 0.46, r=0.17, *p*<.001), wider temporal (0.13 vs 0.15, r=0.15, *p*<.001), and association cortex (0.013 vs 0.025, r=0.66, *p*<.001). We further note that despite the hippocampus being the criterion defining the split between groups (i.e., quantitatively defining Vol+/- and the structure heavily contributing to defining the radiological call MTS+/-), hippocampal attribution did not differ between the MTS−/Vol- and MTS+/Vol+ patients (r=0.03, 95% CI −0.04 to 0.10, p=.45).

#### Where the Advanced model hemispheric attribution contrast increases

We next asked whether hemispheric attribution contrast increased from the Basic to the Advanced model. Both the Advanced and Basic models had strongly lateralized attribution overall. Figure 3E shows however that the Advanced model increased hemispheric contrast in the amygdala (median change +5.00 to +5.50, r=0.99, *p*<.001) and thalamus (+0.32 to +0.38, r=0.35-0.54, all *p*<.001). Outside those two structures, the MTS−/Vol- patients did not have increased lateralization in the hippocampus (Δ: −0.013, 95% CI −0.25 to 0.21, *p*=.57), parahippocampus (Δ: +0.043, −0.04 to 0.11, *p*=.49), or wider temporal regions (Δ: −0.016, −0.03 to 0.00, *p*=.42). Next, we tested whether any lateralization concentration was associated with MTS−/Vol- specifically. Comparing MTS−/Vol- and MTS+/Vol+ directly confirmed a split. No MTS−/Vol- versus MTS+/Vol+ difference was found in the amygdala (r=0.01, 95% CI −0.06 to 0.08, *p*=.74) or thalamus (*p*=.21), establishing them as a global shift in the Advanced model. In contrast, in the parahippocampal and wider temporal structures, the MTS−/Vol− patients had weaker hemispheric attribution contrast than MTS+/Vol+ patients (r=0.34 and 0.35, both *p*<.001).

### Model Value Added

#### Model concordance with the clinical phenotype

Figure 4A displays the Advanced model’s concordance with patient lateralization inside each clinical cell. Accuracy declined monotonically as the clinical reads and volumetry became equivocal or negative: 96.6% (505/523) for MTS+/Vol+, 81.5% (123/151) and 80.8% (156/193) in the single-negative cells (MTS+/Vol- and MTS−/Vol+), and 76.5% (352/460) in the MTS−/Vol- cell (95% CI 72.4-80.2).

**Figure 4.**
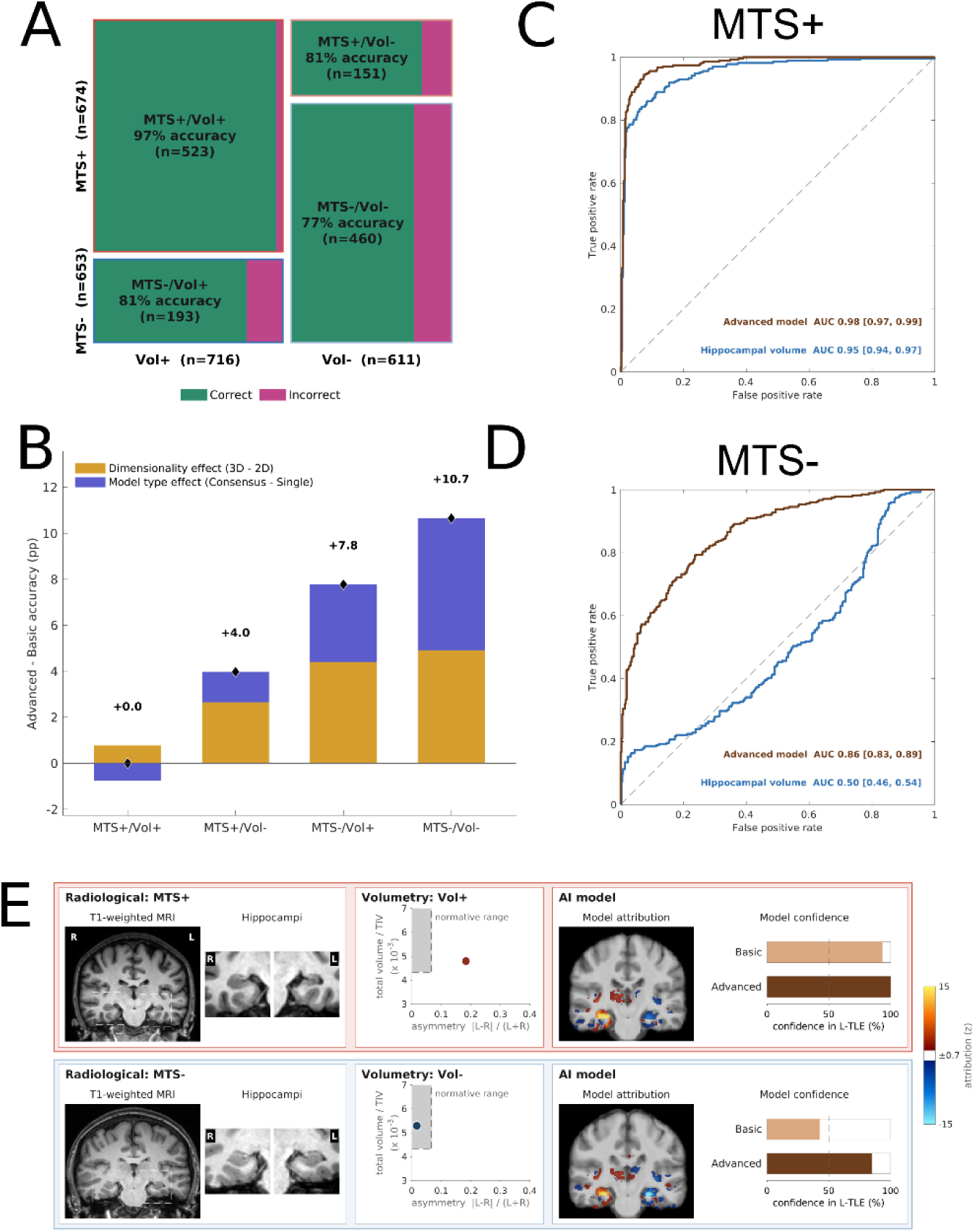
The Advanced model’s advantage lands where the clinical reads are negative. **A)** Accuracy proportions across the 4 clinical cells. Green marks a correct call by the Advanced model and magenta marks an incorrect call. **B)** Advanced-minus-Basic gain per cell in percentage points (pp), stacked into its dimensionality and model-type components with a diamond at the total. **C)** Lateralization receiver operating characteristic curves for the Advanced model and for hippocampal volumetry within the MTS+ stratum (R-TLE as positive class). **D)** Same ROC curves within the MTS− stratum. **E)** Two L-TLE example patients, one MTS+/Vol+ (top) and one MTS−/Vol− (bottom) illustrating how the three reads sit side-by-side. Each row has a coronal T1w with hippocampal close-ups, the patient’s volumetry against the HC normative range, the Advanced model’s attribution map, and the Basic and Advanced models’ confidence in L-TLE. For the MTS-/Vol- patient, this is an example of a patient where the Basic model was incorrect but the Advanced model was correct.

*The* Advanced*-minus-Basic gain*

Figure 4B illustrates a decomposition of the Advanced -minus- Basic difference into dimensionality (i.e., 2D versus 3D) and model-type (i.e., single versus consensus) components. MTS+/Vol+ had no gain associated with the Advanced versus Basic model (+0.0 percentage points, OR=1.00, 95% CI 0.27–3.74) but a significant increase in the MTS−/Vol- cell (+10.7 percentage points, *p*<.001, OR: 2.40, 95% CI 1.60-3.67), an additional 49 patients correctly lateralized.

#### Model versus hippocampal volumetry

Figure 4C and Figure 4D display AUC for hippocampal volume and Advanced model for lateralization, split based on MTS+/- status. For MTS+ (n=674), the Advanced model (0.977, 95% CI 0.967–0.987) was significantly better than the hippocampal volume AUC (ΔAUC=+0.025, 95% CI +0.013 - +0.039, p<.001). However, within MTS− (n=653), the Advanced model reached 0.862 (95% CI 0.834–0.890) which represented a substantial improvement over hippocampal volumetry (ΔAUC=+0.363, 95% CI +0.320 - +0.408, p<.001).

## DISCUSSION

Patients typically receive an MRI in their clinical workup^27^, in which identification of lateralizing imaging features can anchor an early diagnostic hypothesis with downstream effects on clinical workflow including guiding iEEG implantation and invasive neurosurgeries^12,40^. However, 30%–50% of patients with TLE have a MRI read as negative. Here, we ask what a radiological AI assistant could specifically add to radiological reads of MTS− patients. Comparing the Advanced model directly to hippocampal volumetry in MTS− patients, we found volumetry was at chance (AUC=.499) while the Advanced model was at AUC=.862, assigning the correct side of TLE in more than three quarters of patients. The accuracy gained by moving from a Basic to an Advanced architecture was largest in MTS−/Vol- patients (+10.7 percentage points) and absent where both reads were positive (+0.0). Radiological AI assistance therefore adds the most value in challenging cases where existing tools and clinical reads are negative.

### The First Two Reads: The Radiologist and Hippocampal Volumetry

In our clinical read cohort of 1,327 patients, of the 653 radiologically negative reads, volumetry flagged an abnormal hippocampus in 193 and was itself negative in the remaining 460, leading to a sizeable ‘double-negative’ cohort. This ‘double-negative’ MTS-/Vol- cohort evidenced a later age of onset and shorter duration. Because any radiological read, whether clinician, volumetry, or AI, is dependent on imaging features to aid in the localization of the seizure onset zone, the double-negative group is where abnormality is most subtle^6,19^.

The existing clinical options to aid the radiologist on these subtle cases (e.g., NeuroQuant^4,5^), are primarily used for hippocampal reads. This proved to be highly effective in MTS+ patients, with hippocampal volume performing close to ceiling (AUC=.952). However, in patients in which the radiologist had a negative read they performed at chance (AUC=.499). MTS−/Vol- patients were the majority of MTS− patients (70.4%) in which hippocampal volume carries no information. Therefore, volumetry-based tools are likely to have an inherent performance ceiling for negative radiological reads. Indeed, in a prior study using cases later histopathologically confirmed as MTS+ that were read as radiologically negative, whole-hippocampal volume distinguished patients from controls at an AUC of 0.614^41^. The quantitative read currently positioned to support the radiologist therefore struggles where it is needed most. Whether the T1w image holds information in these patients is the question we address.

### The Third Read: What an Advanced AI model can do with a negative read

We found that in MTS− patients, the Advanced model had an increase of AUC +.363 over volumetry. Overall, 508 of the 653 MTS− patients were lateralized correctly, including 352 of the MTS−/Vol- patients (76.5% accuracy). Comparing MTS+ and MTS− reveals that while hippocampal volumetry collapses in MTS− patients (AUC falls from .952 to 0.499), Advanced model performance declines much less (from .977 to .862).

Given the known diffuse pattern of pathology observed in many patients with TLE^15^, it was unknown whether an Advanced model would utilize a widespread network or maintain a strong amygdala–hippocampal complex (AHC) focus. We found that attribution was predominantly AHC-centric and strongly side-specific. Negative values were ipsilateral to the side of TLE and positive values were contralateral to side of TLE (Figure 3C), a pattern also recognizable in individual patients (Figure 4E). Although the model focus was predominantly AHC-centric, attribution did focus to a lesser magnitude on the thalamus and parahippocampal gyrus, which both had a lateralizing rather than merely bilateral disease-related signal. We note that though attribution was low in larger ROIs such as the wider temporal neocortex, this should be interpreted cautiously due to attribution being averaged within atlas regions. Small neocortical abnormalities that vary in location between patients (e.g., focal cortical dysplasias) would therefore be diluted by this averaging.

Model attribution differed by clinical read. MTS−/Vol− patients showed a larger share of attribution in the amygdala and thalamus, and a smaller share in the parahippocampal gyrus and wider temporal cortex relative to MTS+/Vol+ patients. Hippocampal attribution did not differ detectably between the groups, even though the cells are defined by hippocampal asymmetry. The pattern is therefore one of re-allocation rather than abandonment. In MTS−/Vol- patients where the hippocampal volumetric signal is diminished, a greater share of attribution falls on the neighboring amygdala and also the thalamic structures, but the hippocampus does continue to be weighted. Therefore, when hippocampal volumetry is indistinguishable from HC, lateralizing signal appears to remain in the amygdala^42^ and thalamus^43,44^.

### Where Model Complexity Pays Off: Wins in the most subtle cases

Given that clinical decision-making favors models that are interpretable and straightforward^45^, the increase in complexity that often accompanies development of more advanced models demands evidence of utility. Here, we found that the Advanced model increased lateralization accuracy by 6.9 percentage points, representing a ‘rescue’ of 127 patients. Investigating these gains, we identified a 10.7 percentage point increase for MTS−/Vol-, whereas both Basic and Advanced models were at ceiling in the MTS+/Vol+ cases (97% lateralization accuracy). This pattern suggests that attempts to increase model accuracy should be assessed specifically on the hardest cases. Here we demonstrate that 3D convolutions and adding an ensemble consensus provide the most benefit for the very patients for whom the clinical need is greatest.

Further, because architecture advances are often tested singly, it can be difficult to understand whether different developments are simply rescuing the same patients each time. Therefore, we directly compared increases in accuracy related to dimensionality (2D vs 3D) and consensus ensembling. The two factors did not interact (p=.55), consistent with unique contributions rather than one advance duplicating the other. An important note is that more complex models outperform simpler models only when appropriately large training sets are used^17,46^. Therefore, the interpretation of overall performance of a model will always need an interpretation of training sample size.

As a hypothesis for why the Advanced model outperformed the Basic model, we assessed whether hemispheric attribution contrast changed with increased model complexity. Comparing the two models within patients, one of the Advanced model’s main changes was a concentration of attribution on asymmetry chiefly in the amygdala and thalamus. Interestingly, amygdala and thalamic contrast both rose uniformly across cells. In contrast, Advanced attribution increased in the parahippocampal region and wider temporal regions in MTS+/Vol+ patients but not in MTS−/Vol- patients (Figure 3E). Therefore, in seeking to interpret why the Advanced model improved in the MTS−/Vol- group, it appears that subtle image intensity changes within the amygdala and thalamus, rather than more diffuse signal changes, are amplified^47^.

### Clinical Translation: Limitations and next steps

In this study we describe a pathological signal rather than a currently deployable clinical assessment tool. Because we were focused on testing the presence and interpretability of a lateralizing signal in patients with negative MRI reads, patients with bilateral and extratemporal epilepsy were excluded. Therefore, the specificity of this lateralizing signature to TLE is untested. A deployed tool would meet, and need to produce calls on, those patients. In addition, a deployable tool needs to be calibrated^48^ and have its outputs validated by clinical usage in prospective practice^23^. Further, although the cohort presented here is the largest and most heterogenous TLE cohort used for lateralization to our knowledge, there is no guarantee that it generalizes to newer sites^23,49^. Especially given that we focus on the subtlest cases where noise and failure to generalize are the most troubling, this presents a challenge for deployment. Therefore, what we present here is an important step toward an AI-decision support tool, but not one that is ready for full deployment.

A well-known problem with big data is that detailed clinical data are sparse. In our overall cohort of 1848, we lacked a definitive radiological call on MTS for 492 patients. Similarly, clinical data such as age of onset and duration were not available for all 1,848 patients. Related to this, radiological reads were done by a variety of radiologists (e.g., varying levels of experience and approaches) in a variety of situations (e.g., epilepsy specific reads, safety reads) across centers. Finally, we do not have records of whether any of the reads in this study used clinical hippocampal volumetry tools in their assessments. If some did, the radiological and volumetric reads would have an inflated agreement rate.

For future clinical translation, incorporating bilateral cases, calibrating model outputs, adding additional imaging modalities, and demonstrating improved radiological calls prospectively will demonstrate a clinically-ready tool. Ultimately, only controlled studies of how human clinician decisions change when given access to radiological AI tools, coupled with outcome data, can support a claim that implementing AI tools improves localization accuracy and ultimately seizure freedom^50^.

### Conclusion

Nearly half of patients with TLE have an MRI that the neuroradiologist reads as normal, and hippocampal volumetry cannot adequately lateralize TLE in these patients. Our Advanced AI model assigned the correct side in more than three quarters of these double-negative patients by focusing on the amygdala–hippocampal complex and thalamus, suggesting that deep-learning models can identify lateralizing imaging features even when existing interpretations provide the least information.

## Acknowledgements and Funding

The authors acknowledge the NIH Big Data to Knowledge (BD2K) award for foundational support and consortium development (U54 EB020403 to PMT). For a complete list of ENIGMA-related grant support please see here: http://enigma.ini.usc.edu/about-2/funding.

E.K.: NINDS K01NS12483; C.R.M.: NINDS R01NS122827; M.K.M.A. FAPESP 2013/07559-3; M.L.: ‘Current Research Annual Funding’ of the Italian Ministry of Health; E.B.: Grant-RC and 5x1000 voluntary contributions, Italian Ministry of Health; T. B.: Neuro-aCSis Bonn Neuroscience Clinician Scientist Program (2024-12-07), German Federal Ministry of Research, Technology and Space (epi-center.ai); B.C.B.: Canadian Institutes of Health Research; P.B: Italian Ministry of Health - Ricerca Corrente 2025l; L.B.: NIH R01NS110347; V.C.: NIH RF1AG063153; F.C.: FAPESP grant 2013/07559-3; L.C.: Conahcyt (181508, 1782, CF-2023-I-218) and UNAM-DGAPA (IB101712, IG200117, IN213423); K.A.D.: NINDS R01-NS-116504; O.D.: Finding A Cure for Epilepsy and Seizures; P.C.D.: NeuroPace, NIH; Gian Marco Duma was supported by Italian Ministry of Health - Ricerca Corrente 2025; M.G.: Swiss National Science Foundation, Koetser Foundation for Brain Research, Herzog-Egli Foundation, and USZ Innovationspool; T.G.: NINDS K23NS135108; E.B.: Italian Ministry of Health - Ricerca Corrente 2025; ML and RG were supported, in part, by funds from the ‘Current Research Annual Funding’ of the Italian Ministry of Health; E.G.: NCATS UL1TR002378 and KL2TR002381 and NINDS R01NS110347; S.L.: Molson Foundation, Canadian Institutes of Health Research (CIHR), Centre de recherche du CHUS (CRCHUS), Université de Sherbrooke, Pediatric Research Foundation, the Natural Sciences and Engineering Research Council of Canada (NSERC: RGPIN-2025-06138), Fonds de recherche du Québec – Nature et Technologie (FRQNT, 378036), and the Canada Research Chairs program; T. J.O.: NHMRC APP1176426 & APP2034258; H.P.: MRFF RFRHPSI000008; T. R.: German Ministry for Education, Research and Space (BMFTR); K.M.S.: Betty and David Koetser Foundation for Brain Research, Philas Foundation; L.N.S.: NINDS K23 NS093152; N.S.: NINDS K99NS138680, DOD W81XWH2210593; R.J.S.: NINDS R01NS106957, RF1NS033310; D.L.D.: Gerlach Family Endowed Chair of Epilepsy Research; NINDS R01 NS088748; K02 NS070960; P. S.: Ministry of Health Ricerca Corrente 2025; P. M.T.: NINDS R01NS122827; L.V.: MRFF MRF1172076, MRF1200254, MRF2023250; C.L.Y.: CNPQ 403307/2021-0, 445340/2024-0, 315953/2021-7), FAPESP CEPID BRAINN - 2013/07559-3. SMS is supported by the Epilepsy Society.

## Author Contributions

*Conceptualization*: E.K., J.S., K.A.H., E.G., A.Ab., C.R.M..

*Data curation*: E.K., A.S., D.A., S.H., E.G., T.G., C.L.Y., L.S.-S., M.K.M.A., P.Mo., A.Al., H.M.C., E.-C.H., N.S., A.B., J.A., K.M.S., C.F.-A., G.M.D., R.C., T.B., B.S., J.B., M.R.C., Me.L., A.L., L.V., T.J.O., Ma.L., L.S., J.K.K., P.B., L.N.S., Em.B., V.I.-D., B.C.B., P.Ma., C.D., T.S., A.E.V., S.M., L.C., A.I.B., K.A.D., H.P., P.C.D., D.L.D., Z.Z., A.G., A.P., F.C., L.B..

*Formal analysis*: E.K., J.S., K.A.H..

*Funding acquisition*: E.K., E.G., T.G., C.L.Y., M.K.M.A., N.S., S.L., K.M.S., G.M.D., El.B., R.G., T.R., T.B., P.S., T.J.O.,

Ma.L., P.B., L.N.S., M.G., Em.B., B.C.B., L.C., K.A.D., R.J.S., H.P., P.C.D., O.D., D.L.D., F.C., P.M.T., S.M.S., V.D.C., L.B., C.R.M..

*Project administration*: E.K., K.A.H., C.R.M..

*Resources*: S.H., E.G., S.I.T., N.S., G.M.D., R.G., T.R., R.S., A.L., P.S., T.J.O., J.K.K., L.N.S., M.G., Em.B., B.C.B., P.Ma.,

C.D., T.S., S.M., R.K., L.C., A.I.B., K.A.D., R.J.S., N.K.N.F., P.C.D., O.D., A.G., A.P., F.C., P.M.T., S.M.S., V.D.C., L.B., C.R.M..

*Software*: E.K., J.S., K.A.H., A.S..

*Visualization*: E.K., J.S..

*Writing – original draft*: E.K., J.S..

*Writing – review & editing*: E.K., J.S., K.A.H., S.H., E.G., T.G., A.Ab., R.H., S.I.T., C.L.Y., L.S.-S., E.-C.H., N.S., A.B., J.A.,

S.L., C.F.-A., El.B., A.L., P.S., L.V., T.J.O., Ma.L., L.S., J.K.K., L.N.S., M.G., B.C.B., C.D., T.S., A.E.V., S.M., L.C., A.I.B., K.A.D., R.J.S., H.P., D.L.D., F.C., P.M.T., S.M.S., V.D.C., C.R.M..

## Data Availability

Data are available from the ENIGMA-Epilepsy dataset upon reasonable request and with appropriate data-sharing agreements. Data from ECP and CAPES are available from their respective cohort PIs upon reasonable request. The code used for processing the images, modeling, and visualization is noted in their respective sections.

## Use of Artificial Intelligence

Analysis code (MATLAB) for statistical testing and figure generation was written and refactored with the assistance of Claude Code (Anthropic; accessed June-November 2026). The authors specified each analysis, reviewed the generated code, verified the statistical routines against independent implementations, and statistics were reviewed by a human statistician (K.H.). A single pipeline regenerates every reported statistic and figure from the primary data, with all statistics written to output files. AI tools were not used to generate, alter, or select data. Claude was also used to draft and critique portions of the text. The authors reviewed and made final edits on all text.

## SUPPLEMENTARY METHODS

### Statistical Procedures

Continuous and ordinal measures were compared by non-parametric rank tests, unless otherwise stated: Where appropriate, Wilcoxon rank-sum and Wilcoxon signed-rank, both reported with rank-biserial correlation r, and Kruskal-Wallis with ε² = H/(n−1). Categorical variables were tested by chi-square with Cramér’s V, with exact equivalents throughout based on Fisher’s exact test, or the Fisher–Freeman–Halton with 10 000 Monte-Carlo permutations for tables larger than two by two. Classifications of the same patients were compared by McNemar’s exact test with the odds ratio of the discordant pairs. Proportions carry Wilson score intervals (reported as “95% CI”). Medians, effect sizes and differences carry percentile bootstrap intervals, with replicate counts given per analysis.

*Demographics* (Table 1; Supplementary Table 2). Continuous variables were tested pairwise by Wilcoxon rank-sum and categorical variables by exact tests. Variables undefined for controls were compared between L-TLE and R-TLE only. Variable rows form one Holm-adjusted family.

*Clinical partition*: The interval for Cohen’s κ is a 5,000-replicate bootstrap. Disease-severity proxies (age at onset and epilepsy duration) were compared across the four cells by Kruskal–Wallis, Holm-adjusted.

*Attribution*: Attribution magnitude in MTS+/Vol+ and MTS−/Vol− patients was compared by Wilcoxon rank-sum, one test per a-priori region composite, Holm-adjusted. The Basic-to-Advanced change in hemispheric attribution contrast was tested within patients by Wilcoxon signed-rank and compared between cells by rank-sum, Holm-adjusted.

### How the Attribution Maps Were Displayed

For qualitative visualization, each participant’s map was masked, smoothed by normalized convolution over in-mask neighbors (Gaussian, σ=1 voxel), then z-scored against that participant’s own in-mask distribution. Maps are displayed with voxels selected on |value| above the 82nd percentile (arbitrary display threshold which affects nothing quantitative) and drawn with their sign on a neutral scale. This is a display choice only, and no voxelwise inference was performed.

### Model Image Preprocessing

Each coronal plane was zero-padded from 113 × 113 to 128 × 128 voxels so that the in-plane matrix is a power of two, and the anterior–posterior axis was cropped to remove slices containing no anatomical information (i.e., entirely black slices). Image intensities were normalized per scan using all voxels in the volume.

**Supplementary Table 1.**
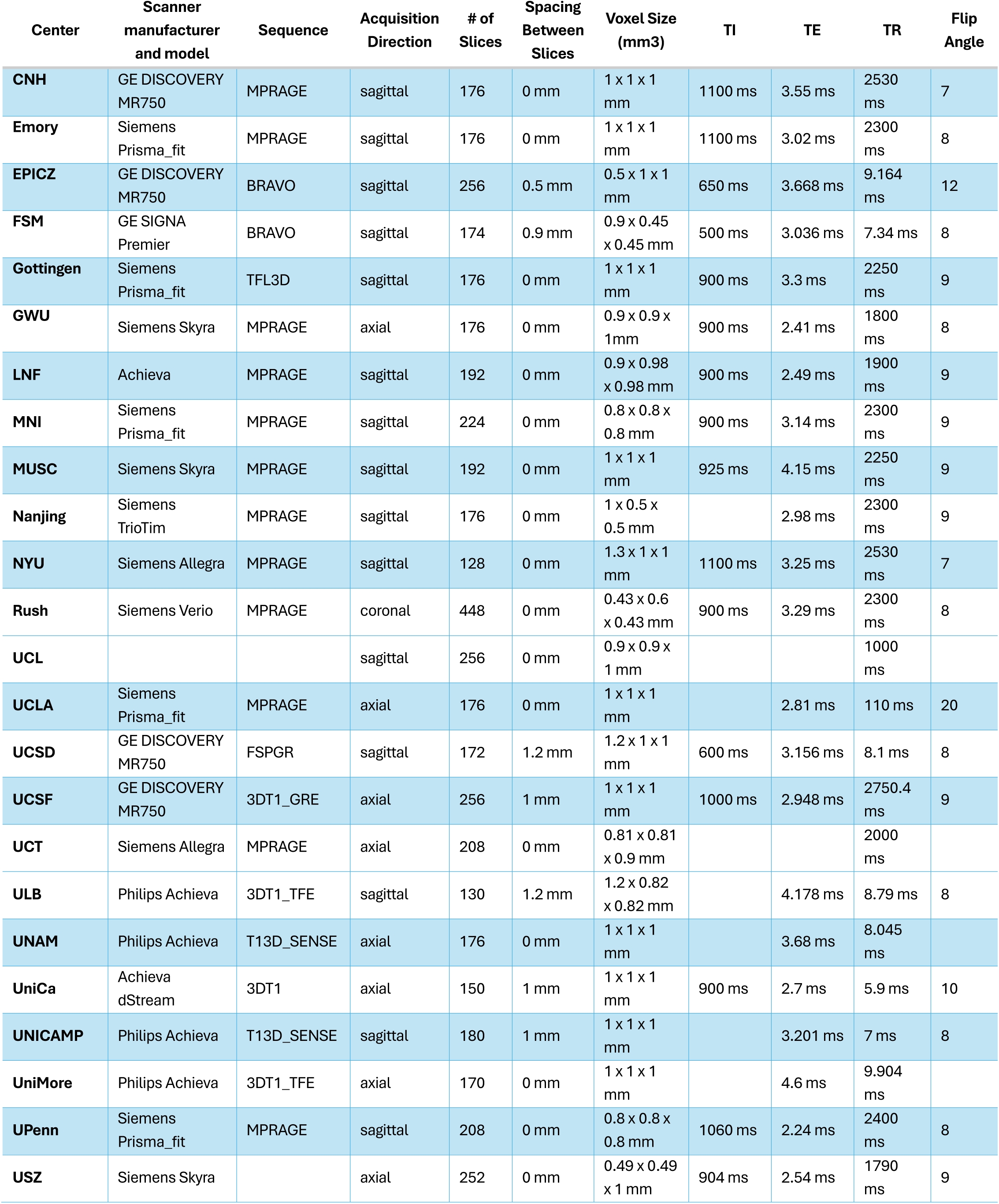
ENIGMA Site Scan Parameters.

**Supplementary Table 2.** Clinical and Demographic Features of the Clinical Read Cohort.

|  | HC | L-TLE | R-TLE | HC vs TLE Stats | L-TLE vs R-TLE Stats |
|---|---|---|---|---|---|
| N | 1292 | 779 | 548 | 1292 |  |
| Age, median years [IQR] | 31.0 [25.0-44.0] | 39.0 [29.0-47.4] | 40.0 [31.4-49.0] | z=-10.54; *p*<0.001, r=-0.24 | z=-1.15; *p*=.248, r=-0.04 |
| Sex (Male/Female) | 533/736 | 325/451 | 220/326 | FET; *p*=.69, V=0.01 | FET; *p*=.57, V=0.02 |
| Handedness (Right/Left/Ambi) | 532/28/1 | 371/46/6 | 252/26/5 | FFH; *p*<.001, V=0.12 | FFH; *p*=.748, V=0.03 |
| Mesial temporal sclerosis (yes/no) | - | 402/377 | 272/276 | - | FET; *p*=.503, V=0.02 |
| Engel outcome, operated (I/II-IV) | - | 111/49 | 93/43 | - | FET; *p*=.900, V=0.01 |
| Age at seizure onset, median years [IQR] | - | 16.0 [7.0-25.0] | 15.0 [7.0-24.0] | - | z=0.28; *p*=.779, r=0.01 |
| Epilepsy duration, median years [IQR] | - | 21.0 [9.0-33.0] | 21.2 [12.0-34.9] | - | z=-1.09; *p*=.276, r=-0.05 |
| Number of ASMs, median [IQR] | - | 2.0 [1.0-3.0] | 2.0 [2.0-3.0] | - | z=-1.99; *p*=.047, r=-0.11 |
| Total intracranial volume, median mL [IQR] | 1434 [1339-1547] | 1419 [1316-1546] | 1408 [1289-1532] | z=3.03; *p*=.002, r=0.07 | z=0.99; *p*=.324, r=0.03 |
| Image quality rating, median [IQR] | 2.25 [2.07-2.48] | 2.36 [2.17-2.58] | 2.36 [2.16-2.53] | z=-8.28; *p*<.001, r=-0.19 | z=1.06; *p*=.291, r=0.03 |
| Surface Euler number, median [IQR] | 3 [2-3] | 3 [2-3] | 3 [2-3] | z=-4.66; *p*<.001, r=-0.11 | z=-0.60; *p*=.546, r=-0.02 |

Categorical variables are listed as N. Continuous variables are listed as Median [IQR].
HC=Healthy Control; TLE=Temporal Lobe Epilepsy; MTS=Mesial Temporal Sclerosis; ASM=Anti-Seizure Medication; IQR=Inter-Quartile Range; FFH=Fisher-Freeman-Halton test; FET=Fisher’s Exact Test

## References

1. Muhlhofer W, Tan Y, Mueller SG, Knowlton R. MRI -negative temporal lobe epilepsy—What do we know? Epilepsia. 2017;58(5):727–742. doi:10.1111/epi.13666

2. Wiebe S. Epidemiology of temporal lobe epilepsy. Can J Neurol Sci. 2000;27(S1):S6–S10.

3. Bernasconi A, Cendes F, Theodore WH, et al. Recommendations for the use of structural magnetic resonance imaging in the care of patients with epilepsy: A consensus report from the International League Against Epilepsy Neuroimaging Task Force. Epilepsia. 2016;60(6):1054–1068. doi:10.1111/epi.15612

4. Azab M, Carone M, Ying SH, Yousem DM. Mesial temporal sclerosis: accuracy of NeuroQuant versus neuroradiologist. Am J Neuroradiol. 2015;36(8):1400–1406.

5. Louis S, Morita-Sherman M, Jones S, et al. Hippocampal sclerosis detection with neuroquant compared with neuroradiologists. Am J Neuroradiol. 2020;41(4):561–567.

6. Gleichgerrcht E, Kaestner E, Hassanzadeh R, et al. Redefining diagnostic lesional status in temporal lobe epilepsy with artificial intelligence. Brain. Published online 2025:awaf020.

7. Schuele S, Busch RM, Frauscher B, et al. Seminars in epileptology: Presurgical epilepsy evaluation. Epileptic Disord. 2025;27(6):1105–1147. doi:10.1002/epd2.70105

8. Gill RS, Deleo F, Bernhardt B, Wiebe S, Bernasconi N, Bernasconi A. MRI -negative epilepsy: A systematic review and meta-analysis. Epilepsia. 2025;66(12):4636–4646. doi:10.1111/epi.18616

6. Bell ML, Rao S, So EL, et al. Epilepsy surgery outcomes in temporal lobe epilepsy with a normal MRI. Epilepsia. 2006;50(6):2053–2060.

10. Fong JS, Jehi L, Najm I, Prayson RA, Busch R, Bingaman W. Seizure outcome and its predictors after temporal lobe epilepsy surgery in patients with normal MRI. Epilepsia. 2011;52(8):1363–1401.

11. Wang ZI, Jones SE, Jaisani Z, et al. Voxel-based morphometric magnetic resonance imaging ( MRI ) postprocessing in MRI -negative epilepsies. Ann Neurol. 2015;77(6):1060–1075. doi:10.1002/ana.24407

12. Pandya V, Janecek JK, LaRocque JJ, et al. Intracranial EEG findings and outcomes in MRI-negative epilepsy with temporal lobe semiology and scalp EEG features. Epilepsy Behav. 2026;178:110663. doi:10.1016/j.yebeh.2026.110663

13. Struck AF, Westover MB. Variability in clinical assessment of neuroimaging in temporal lobe epilepsy. Seizure. 2015;30:132–135. doi:10.1016/j.seizure.2015.06.011

14. McDonald CR, Hagler Jr DJ, Ahmadi ME, et al. Regional neocortical thinning in mesial temporal lobe epilepsy. Epilepsia. 2008;46(5):764–803.

15. Whelan CD, Altmann A, Botía JA, et al. Structural brain abnormalities in the common epilepsies assessed in a worldwide ENIGMA study. Brain. 2018;141(2):361–408. doi:10.1063/brain/awx341

16. Gleichgerrcht E, Munsell B, Keller SS, et al. Radiological identification of temporal lobe epilepsy using artificial intelligence: a feasibility study. Brain Commun. 2022;4(2):fcab284. doi:10.1063/braincomms/fcab284

17. Kaestner E, Hassanzadeh R, Gleichgerrcht E, et al. Adding the third dimension: 3D convolutional neural network diagnosis of temporal lobe epilepsy. Brain Commun. 2024;6(5):fcae346. doi:10.1063/braincomms/fcae346

18. Kaestner E, Sawant J, Arienzo D, et al. Disease detection and classification in temporal lobe epilepsy: step-wise versus simultaneous AI decision models in a multisite neuroimaging study. Brain Commun. Published online 2026:fcag253.

16. Caldairou B, Foit NA, Mutti C, et al. MRI-Based Machine Learning Prediction Framework to Lateralize Hippocampal Sclerosis in Patients With Temporal Lobe Epilepsy. Neurology. 2021;67(16). doi:10.1212/WNL.0000000000012666

20. Ripart M, DeKraker J, Eriksson MH, et al. Automated and Interpretable Detection of Hippocampal Sclerosis in Temporal Lobe Epilepsy: AID - HS. Ann Neurol. 2025;67(1):62–75. doi:10.1002/ana.27086

21. Kaestner E, Rao J, Chang AJ, et al. Convolutional Neural Network Algorithm to Determine Lateralization of Seizure Onset in Patients With Epilepsy: A Proof-of-Principle Study. Neurology. 2023;101(3):e324–e335. doi:10.1212/WNL.0000000000207411

22. Jehi L. The Epileptogenic Zone: Concept and Definition. Epilepsy Curr. 2018;18(1):12–16. doi:10.5668/1535-7567.18.1.12

23. Chen J, Sahlas E, Zhou Y, et al. Use of artificial intelligence in magnetic resonance imaging across the epileptic patient’s journey: A meta-analysis of four clinical applications. Epilepsia. 2026;67(8):4164–4206. doi:10.1002/epi.70254

24. Koutsouvelis P, Ermans SJE, Volmer L, et al. Localizing the epileptogenic zone using deep learning and neuroimaging: A systematic review. Seizure Eur J Epilepsy. 2026;137:121–137. doi:10.1016/j.seizure.2026.03.002

25. Sisodiya SM, Whelan CD, Hatton SN, et al. The ENIGMA-EPILEPSY working group: Mapping disease from large data sets. Hum Brain Mapp. Published online May 26, 2020:hbm.25037. doi:10.1002/hbm.25037

26. Cook CJ, Hwang G, Mathis J, et al. Effective Connectivity Within the Default Mode Network in Left Temporal Lobe Epilepsy: Findings from the Epilepsy Connectome Project. Brain Connect. 2016;6(2):174–183. doi:10.1086/brain.2018.0600

27. Scheffer IE, Berkovic S, Capovilla G, et al. ILAE classification of the epilepsies: Position paper of the ILAE Commission for Classification and Terminology. Epilepsia. 2017;58(4):512–521. doi:10.1111/epi.13706

28. Gaser C, Dahnke R, Thompson PM, Kurth F, Luders E, Initiative ADN. CAT: a computational anatomy toolbox for the analysis of structural MRI data. Gigascience. 2024;13:giae046.

26. Paszke A, Gross S, Massa F, et al. PyTorch: An Imperative Style, High-Performance Deep Learning Library.

30. Tan M, Le QV. EfficientNetV2: Smaller Models and Faster Training. arXiv. Preprint posted online June 23, 2021:arXiv:2104.00268. doi:10.48550/arXiv.2104.00268

31. Rahman MM, Calhoun V, Plis S. Deep learning interpretability in neuroimaging: A comprehensive survey and methodological recommendations. Imaging Neurosci. 2026;4:IMAG.a.1126. doi:10.1162/IMAG.a.1126

32. Sundararajan M, Taly A, Yan Q. Axiomatic Attribution for Deep Networks.

33. Guo KH, Chaudhari NN, Jafar T, et al. Anatomic Interpretability in Neuroimage Deep Learning: Saliency Approaches for Typical Aging and Traumatic Brain Injury. Neuroinformatics. 2024;22(4):561–606. doi:10.1007/s12021-024-06664-2

34. Kokhlikyan N, Miglani V, Martin M, et al. Captum: A unified and generic model interpretability library for PyTorch. *arXiv*. Preprint posted online September 16, 2020:arXiv:2006.07866. doi:10.48550/arXiv.2006.07866

35. Rolls ET, Huang CC, Lin CP, Feng J, Joliot M. Automated anatomical labelling atlas 3. NeuroImage. 2020;206:116186. doi:10.1016/j.neuroimage.2016.116186

36. Farid N, Girard HM, Kemmotsu N, et al. Temporal lobe epilepsy: quantitative MR volumetry in detection of hippocampal atrophy. Radiology. 2012;264(2):542–550.

37. Cascino GD, Jack CR, Parisi JE, et al. Magnetic resonance imaging–based volume studies in temporal lobe epilepsy: Pathological correlations. Ann Neurol. 1661;30(1):31–36. doi:10.1002/ana.410300107

38. Varoquaux G, Colliot O. Evaluating Machine Learning Models and Their Diagnostic Value. In: Colliot O, ed. Machine Learning for Brain Disorders. Vol 167. Neuromethods. Springer US; 2023:601–630. doi:10.1007/678-1-0716-3165-6_20

36. Nadeau C, Bengio Y. Inference for the Generalization Error.

40. Jayakar P, Gotman J, Harvey AS, et al. Diagnostic utility of invasive EEG for epilepsy surgery: Indications, modalities, and techniques. Epilepsia. 2016;57(11):1735–1747. doi:10.1111/epi.13515

41. Masaki H, Watanabe K, Kakeda S, et al. Hippocampal sclerosis without visually detectable hippocampal MRI abnormalities: automated subfield volumetric analysis. Jpn J Radiol. 2020;38(11):1020–1027. doi:10.1007/s11604-020-01016-y

42. Venkatesan S, Babajani-Feremi A, Patel K, Roper SN, Kalamangalam G. Amygdalar volume asymmetry informs laterality in temporal lobe epilepsy: MRI-SEEG study. Seizure Eur J Epilepsy. 2025;126:58–63. doi:10.1016/j.seizure.2025.02.006

43. Gleichgerrcht E, Munsell BC, Alhusaini S, et al. Artificial intelligence for classification of temporal lobe epilepsy with ROI-level MRI data: A worldwide ENIGMA-Epilepsy study. NeuroImage Clin. 2021;31:102765. doi:10.1016/j.nicl.2021.102765

44. Mueller SG, Laxer KD, Barakos J, et al. Involvement of the thalamocortical network in TLE with and without mesiotemporal sclerosis. Epilepsia. 2010;51(8):1436–1445. doi:10.1111/j.1528-1167.2006.02413.x

45. Rudin C. Stop explaining black box machine learning models for high stakes decisions and use interpretable models instead. Nat Mach Intell. 2016;1(5):206–215. doi:10.1038/s42256-016-0048-x

46. Abrol A, Fu Z, Salman M, et al. Deep learning encodes robust discriminative neuroimaging representations to outperform standard machine learning. Nat Commun. 2021;12(1):1. doi:10.1038/s41467-020-20655-6

47. Arun N, Gaw N, Singh P, et al. Assessing the Trustworthiness of Saliency Maps for Localizing Abnormalities in Medical Imaging. Radiol Artif Intell. 2021;3(6):e200267. doi:10.1148/ryai.2021200267

48. Van Calster B, McLernon DJ, Van Smeden M, Wynants L, Steyerberg EW. Calibration: the Achilles heel of predictive analytics. BMC Med. 2016;17(1):230. doi:10.1186/s12616-016-1466-7

46. Kaas H, Prener M, Ganz M, Knudsen GM, Pinborg LH, Beliveau V. Independent evaluation of deep learning models for detecting focal cortical dysplasia. Epilepsy Res. 2026;223:107778. doi:10.1016/j.eplepsyres.2026.107778

50. Yu F, Moehring A, Banerjee O, Salz T, Agarwal N, Rajpurkar P. Heterogeneity and predictors of the effects of AI assistance on radiologists. Nat Med. 2024;30(3):837–846. doi:10.1038/s41561-024-02850-w

